# Risk of gambling harm and associated mental health and welfare needs among a large sample of serving UK Armed Forces personnel

**DOI:** 10.64898/2026.12.29.26371678

**Authors:** Daniel Leightley, Charlotte Williamson, Simon Dymond, Amos Simms

## Abstract

We examined lifetime gambling participation and past-year risk of gambling harm in relation to mental health and welfare among serving UK Armed Forces personnel. We analysed 15 cross-sectional Operational Mental Health Needs Evaluation surveys conducted between November 2022 and February 2024. We used logistic regression models adjusted for Service, gender, age, ethnicity, rank and deployment history. Of 7,161 eligible respondents, 6,371 were included in the analysis. Overall, 2,486 respondents (39.0%, 95% CI 37.8 to 40.2) reported having ever gambled. These respondents completed the three-item Problem Gambling Severity Index Short Form (PGSI-SF) for the previous 12 months. Their scores indicated non-problem gambling in 1,956 (78.7%), low risk in 190 (7.6%), moderate risk in 233 (9.4%) and problem gambling in 107 (4.3%). The 340 respondents who met the moderate-risk or problem gambling threshold represented 13.7% of those who had ever gambled and 5.3% of the full sample. Among respondents who had ever gambled, moderate-risk or problem gambling was associated with harmful alcohol use (adjusted odds ratio [aOR] 3.47, 95% CI 2.42 to 4.97), financial stress (aOR 2.80, 95% CI 2.02 to 3.88), suicidal ideation (aOR 2.62, 95% CI 1.80 to 3.81) and probable post-traumatic stress disorder (aOR 2.47, 95% CI 1.65 to 3.70). These findings support evaluating confidential ways to identify and address gambling difficulties when serving personnel seek help for alcohol use, mental health symptoms or financial pressures.

## Introduction

Gambling-related harm is a public health concern in the United Kingdom (UK), affecting financial security, mental health, relationships and social functioning (Goyder et al., 2020; Johnstone & Regan, 2020; Jones, Boering, et al., 2025). In the 2024 Gambling Survey for Great Britain, 48% of adults aged 18 years or older reported gambling in the previous four weeks and 2.7% scored eight or more on the nine-item Problem Gambling Severity Index (PGSI) (Gambling Survey for Great Britain (GSGB), n.d.) (Ferris & Wynne, n.d.). The National Institute for Health and Care Excellence (NICE) identifies Armed Forces personnel as an occupational group who may be at increased risk of gambling-related harm (NICE guideline NG248).

Research on gambling among serving UK Armed Forces personnel remains limited compared to the established literature on alcohol use and mental health harms (Champion et al., 2022; Irizar et al., 2020; Jones, Champion, et al., 2025; Pritchard & Dymond, 2022; Stevelink et al., 2018; Treacy et al., n.d.). Existing studies of serving personnel have identified associations with age, gender, rank and psychological symptoms (Jones, Champion, et al., 2025; Pritchard & Dymond, 2022). Qualitative research has also described deployment-related experiences, separation from family, social norms around gambling and drinking, and concerns about stigma or career consequences when seeking help (Champion et al., 2022). Importantly, these factors may be relevant to gambling behaviour and disclosure, but do not establish that military service itself causes gambling-related harm.

Research amongst UK Armed Forces veterans has described effects of gambling problems on family relationships (Dighton et al., 2018) and associations between gambling motivations and post-traumatic stress disorder (PTSD) symptoms(Dighton et al., 2022). This evidence highlights potentially overlapping psychological and social needs, although findings from former personnel cannot be assumed to apply to those currently serving.

In a survey of 1,447 serving Royal Air Force (RAF) personnel, the authors found some level of PGSI-defined gambling risk in 12.5%, including 1.6% classified as problem gambling. Younger age, male gender and non-commissioned rank were associated with greater risk (Pritchard & Dymond, 2022). Qualitative interviews with serving RAF personnel identified a degree of normalisation of gambling and alcohol use, alongside stigma, concerns about career implications and barriers to seeking help (Champion et al., 2022). A separate cross-sectional study of 608 serving personnel found associations between gambling-related risk, demographic characteristics, anxiety and PTSD symptoms (Jones, Champion, et al., 2025). These studies indicate a need for further tri-service evidence, while differences in instruments and recruitment limit direct comparison of estimates.

We aimed to describe lifetime gambling participation and past-year risk of gambling harm among serving Royal Navy and Royal Marines (RN/RM), Army and RAF personnel. We examined demographic, military, mental health and welfare factors associated with participation in the full sample and with moderate-risk or problem gambling among respondents who had ever gambled.

## Methods

### Participants and ethics

We conducted a secondary cross-sectional analysis of pooled data from the Operational Mental Health Needs Evaluation (OMHNE), a programme of anonymous cross-sectional surveys of defined UK Armed Forces populations assessing mental health, wellbeing, occupational experiences, and support needs. Sixteen OMHNEs were conducted between November 2022 and February 2024, with electronic questionnaires administered via REDCap (Harris et al., 2009). In each OMHNE, all eligible personnel were invited to participate. Participation was voluntary and anonymous.

We excluded Civil Service respondents and all respondents from the survey that omitted the gambling module. This left 7,161 eligible serving Regular and Reserve personnel across 15 surveys. The estimated response rate was 54.2%, based on an eligible population of approximately 13,212. Of the 7,161 eligible respondents, 6,372 answered the lifetime gambling question (Supplementary Table S1). Of the 789 who did not answer it, 779 had also left the immediately preceding alcohol use question unanswered. We excluded one respondent who reported having gambled but lacked a classifiable gambling risk score, leaving 6,371 respondents.

The UK Ministry of Defence Research Ethics Committee gave ethical approval for this study (2173/MODREC/22, 19 August 2022). All participants provided informed consent before completing the questionnaire.

### Measures

#### Gambling

Participants were asked whether they had ever gambled. Those reporting gambling were classified using the three-item Problem Gambling Severity Index Short Form (PGSI-SF) (Gambling Commission, 2021; Volberg & Williams, 2012). Each item was scored from 0 (never) to 3 (almost always), giving a total score of 0 to 9. Four scoring categories were used: non-problem gambling (0), low risk (1), moderate risk (2 to 3) and problem gambling (4 to 9). The question set was framed around gambling in the previous 12 months. Respondents who answered ‘no’ formed the non-gambling group.

#### Mental health and wellbeing

Psychological distress was assessed using the 12-item General Health Questionnaire (GHQ-12) (Goldberg et al., 1997), items summed, to provide a total ranging from 0 to 12. A threshold of four or more was used to define caseness for psychological distress. Probable PTSD was assessed using the 20-item PTSD Checklist for DSM-5 (PCL-5) (Blevins et al., 2015). Total scores ranged from 0 to 80, with a threshold of ≥38 indicating probable PTSD. Alcohol use was assessed using the 10-item Alcohol Use Disorders Identification Test (AUDIT) (Saunders et al., 1993). Total scores ranged from 0 to 40, with thresholds of ≥8 and ≥16 indicating alcohol misuse and harmful alcohol use.

Burnout was assessed using the 12-item Burnout Assessment Tool (BAT-12) (Hadžibajramović et al., 2022). Mean scores ranged from 1 to 5, with a threshold of ≥2.96 indicating a high risk of burnout. Additional questions captured suicidal ideation, suicide attempts, self-harm, cohesion, leadership and morale, while financial stress, bullying and loneliness were assessed using individual home-stress items.

#### Service and sociodemographic characteristics

The questionnaire recorded Service, Regular or Reserve status, self-reported gender, age band, ethnicity, rank and cumulative deployment history across military service.

### Statistical analysis

Analyses were conducted in Stata/MP 18.5 and were unweighted, exploratory and cross-sectional. Participant characteristics were summarised as frequencies and percentages, with Wilson 95% confidence intervals (CIs) for key gambling outcomes overall and by Service and gender.

We examined lifetime gambling participation (ever versus never) among all 6,371 respondents and past-year moderate-risk or problem gambling (PGSI-SF ≥2) versus non-problem or low-risk gambling (PGSI-SF 0–1) among the 2,486 who had ever gambled.

Pearson’s chi-squared tests assessed unadjusted differences by Service and gender. Multinomial logistic regression estimated relative risk ratios (RRRs) across all four PGSI-SF categories, with non-problem gambling as the reference. Estimates based on small counts were interpreted cautiously.

Logistic regression estimated unadjusted and adjusted odds ratios (ORs and aORs) with 95% CIs by Service, using RN/RM as the reference. Prespecified covariates included gender, age band, ethnicity, rank and cumulative deployment history. All models used robust standard errors without adjustment for survey clustering. Adjusted analyses used complete cases. Gender comparisons and adjusted models were restricted to male and female respondents, with the remaining 77 retained in overall and Service-specific descriptive estimates.

Separate logistic regression models examined associations between each health or welfare indicator and both gambling outcomes, adjusting for Service and the same covariates.

Supplementary analyses among those who had ever gambled treated moderate-risk or problem gambling as the exposure and each indicator as the outcome. Suicide attempts and self-harm were reported descriptively owing to small event counts.

## Results

### Sample characteristics

The sample included 6,371 personnel, representing 370 RN/RM, 5,001 Army and 1,000 RAF respondents. Most were Regular personnel (6,134; 96.3%), and 237 (3.7%) were Reservists.

There were 5,325 male respondents (83.6%), 969 female respondents (15.2%) and 77 (1.2%) who reported another gender or did not disclose it. The largest age group was 25 to 34 years (2,134; 33.5%). See Table 1 for further details.

**Table 1:** Participant characteristics, overall and by service branch.

| **Variable** | **Category** | **Overall, *n* (%) N=6,371** | **RN/RM, *n* (%) N=370** | **Army, *n* (%) N=5,001** | **RAF, *n* (%) N=1,000** |
|---|---|---|---|---|---|
| Service status | Regular | 6,134 (96.3) | 366 (98.9) | 4,816 (96.3) | 952 (95.2) |
|  | Reserve | 237 (3.7) | 4 (1.1) | 185 (3.7) | 48 (4.8) |
| Gender | Male | 5,325 (83.6) | 255 (68.9) | 4,383 (87.6) | 687 (68.7) |
|  | Female | 969 (15.2) | 107 (28.9) | 566 (11.3) | 296 (29.6) |
|  | Other/not disclosed | 77 (1.2) | 8 (2.2) | 52 (1.0) | 17 (1.7) |
| Age (years) | Under 25 | 1,088 (17.1) | 23 (6.2) | 982 (19.6) | 83 (8.3) |
|  | 25 to 34 | 2,134 (33.5) | 106 (28.6) | 1,807 (36.1) | 221 (22.1) |
|  | 35 to 44 | 1,902 (29.9) | 136 (36.8) | 1,433 (28.7) | 333 (33.3) |
|  | 45+ | 1,247 (19.6) | 105 (28.4) | 779 (15.6) | 363 (36.3) |
| Ethnicity | White | 5,250 (83.1) | 345 (95.3) | 3,939 (79.2) | 966 (98.3) |
|  | Nepalese | 515 (8.2) | - | 514 (10.3) | 1 (0.1) |
|  | Fijian | 185 (2.9) | - | 185 (3.7) | - |
|  | Other minority ethnic groups | 368 (5.8) | 17 (4.7) | 335 (6.7) | 16 (1.6) |
| Rank | OF3+ | 1,406 (22.1) | 151 (40.8) | 864 (17.3) | 391 (39.1) |
|  | OF1-2 | 534 (8.4) | 35 (9.5) | 410 (8.2) | 89 (8.9) |
|  | OR5-9 | 1,476 (23.2) | 86 (23.2) | 1,131 (22.6) | 259 (25.9) |
|  | OR3-4 | 1,696 (26.6) | 75 (20.3) | 1,472 (29.5) | 149 (14.9) |
|  | OR1-2 | 1,256 (19.7) | 23 (6.2) | 1,121 (22.4) | 112 (11.2) |
| Cumulative deployment | None | 2,294 (36.1) | 115 (31.2) | 1,729 (34.7) | 450 (45.2) |
|  | Under 4 months | 830 (13.1) | 60 (16.3) | 657 (13.2) | 113 (11.4) |
|  | 4 to 12 months | 2,269 (35.7) | 101 (27.4) | 1,792 (35.9) | 376 (37.8) |
|  | Over 12 months | 958 (15.1) | 92 (25.0) | 810 (16.2) | 56 (5.6) |

Note: OF denotes a commissioned officer rank and OR denotes another rank.

### Gambling-related risk

Of the 6,371 respondents, 2,486 (39.0%; 95% CI 37.8 to 40.2) reported ever having gambled. Across the full sample, 8.3% (95% CI 7.7 to 9.0) were classified as having at least low-risk gambling, including 1.7% (95% CI 1.4 to 2.0) classified as problem gambling.

Moderate-risk or problem gambling was identified in 340 respondents, representing 5.3% (95% CI 4.8 to 5.9) of the full sample and 13.7% (95% CI 12.4 to 15.1) of those reporting gambling (Table 2).

**Table 2:** Unweighted gambling participation and PGSI short-form risk, overall and by Service.

| **Gambling** | **Overall, *n*; %** | **RN/RM, *n*; %** | **Army, *n*; %** | **RAF, n; %** |
|---|---|---|---|---|
| Non-gambling | 3,885 (61.0) | 248 (67.0) | 3,018 (60.3) | 619 (61.9) |
| Non-problem gambling (0) | 1,956 (30.7) | 103 (27.8) | 1,542 (30.8) | 311 (31.1) |
| Low-risk gambling (1) | 190 (3.0) | 10 (2.7) | 145 (2.9) | 35 (3.5) |
| Moderate-risk gambling (2 to 3) | 233 (3.7) | 7 (1.9) | 202 (4.0) | 24 (2.4) |
| Problem gambling (4 to 9) | 107 (1.7) | 2 (0.5) | 94 (1.9) | 11 (1.1) |

### Sociodemographic and military associations

Female respondents had lower adjusted odds of gambling participation than male respondents (aOR 0.23; 95% CI 0.19 to 0.27), consistent with the wider population. Compared with those younger than 25 years, participation was more likely at ages 25 to 34 (aOR 1.31; 95% CI 1.09 to 1.59) and 35 to 44 years (aOR 1.27; 95% CI 1.01 to 1.60), and less likely at 45 years or older (aOR 0.70; 95% CI 0.53 to 0.92). In a supplementary sensitivity analysis comparing those with scores indicative of non-problem gambling with non-gambling, there was no adjusted service difference (Supplementary Table S2A). Participation was also associated with rank and ethnicity; full adjusted estimates are provided in Supplementary Table S2A.

Among respondents who had ever gambled, those aged 45 years or older (aOR 0.44; 95% CI 0.21 to 0.92) and at OF3+ (aOR 0.25; 95% CI 0.12 to 0.55) or OF1–2 rank (aOR 0.34; 95% CI 0.17 to 0.67) had lower adjusted odds of moderate-risk/problem gambling. Respondents from other minority ethnic groups had higher adjusted odds than White respondents (aOR 1.95; 95% CI 1.25 to 3.05). There was no association with cumulative deployment (Supplementary Table S2A).

### Service and gender differences

Gambling participation was recorded in 122 RN/RM (33.0%), 1,983 Army (39.7%) and 381 RAF respondents (38.1%; *p*=0.032). Participation was higher among male (2,298; 43.2%) than female respondents (159; 16.4%; *p*<0.001). Among those that had gambled, moderate-risk/problem gambling was identified in 9 RN/RM (7.4%), 296 Army (14.9%) and 35 RAF respondents (9.2%; *p*=0.001), and in 322 male (14.0%) versus 13 females (8.2%; *p*=0.038). Figures 1 and 2 show the unadjusted gender-specific patterns. The distribution across gambling caseness also differed by Service in an exploratory comparison (*p*=0.027), although several counts were small (Figure 3).

**Figure 1:**
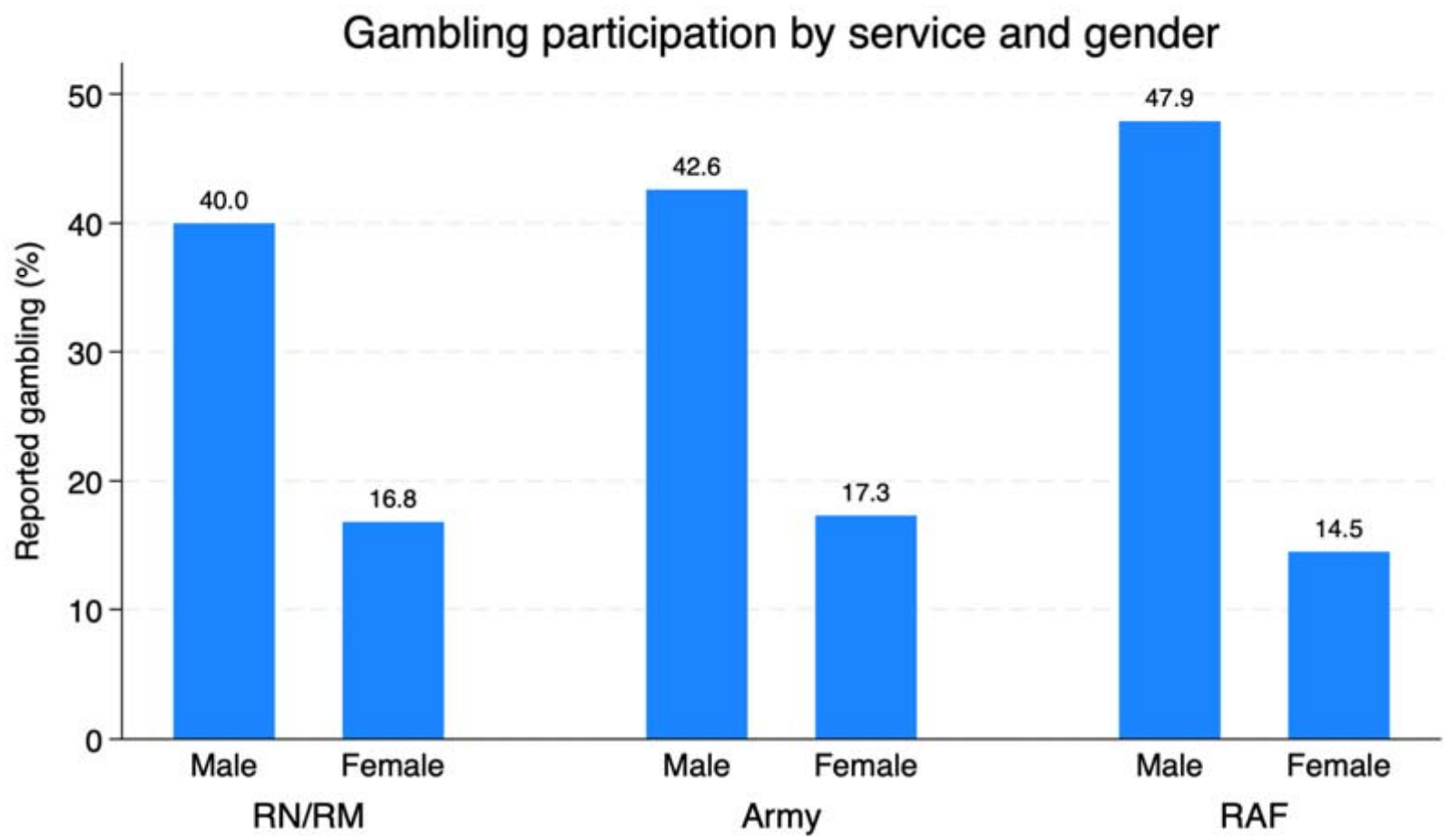
Unweighted percentage of respondents who had ever gambled, by Service and gender (male or female).

**Figure 2:**
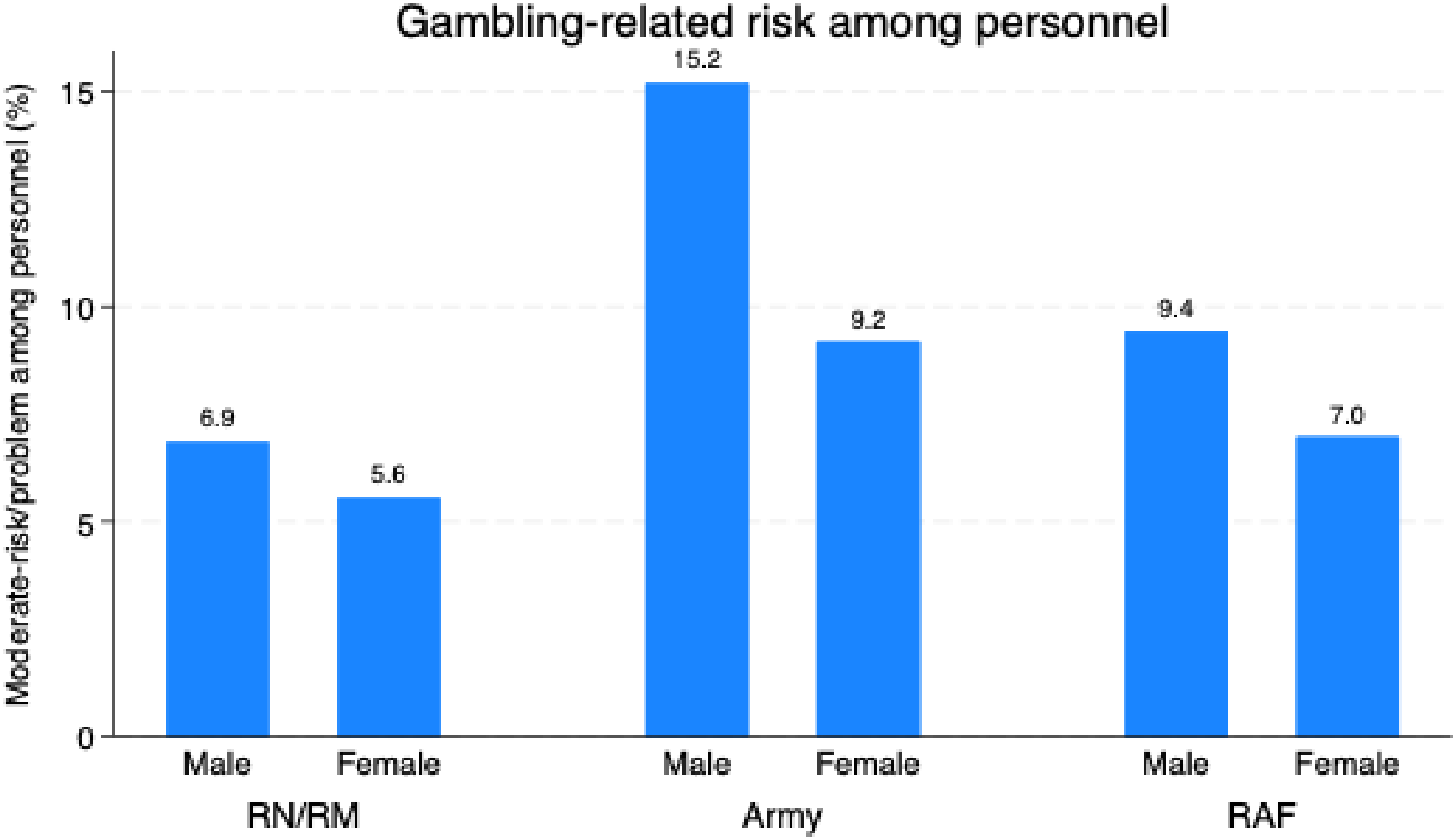
Unweighted percentage with past-year moderate-risk or problem gambling (PGSI-SF ≥2) among respondents who had ever gambled, by Service and gender (male or female).

**Figure 3:**
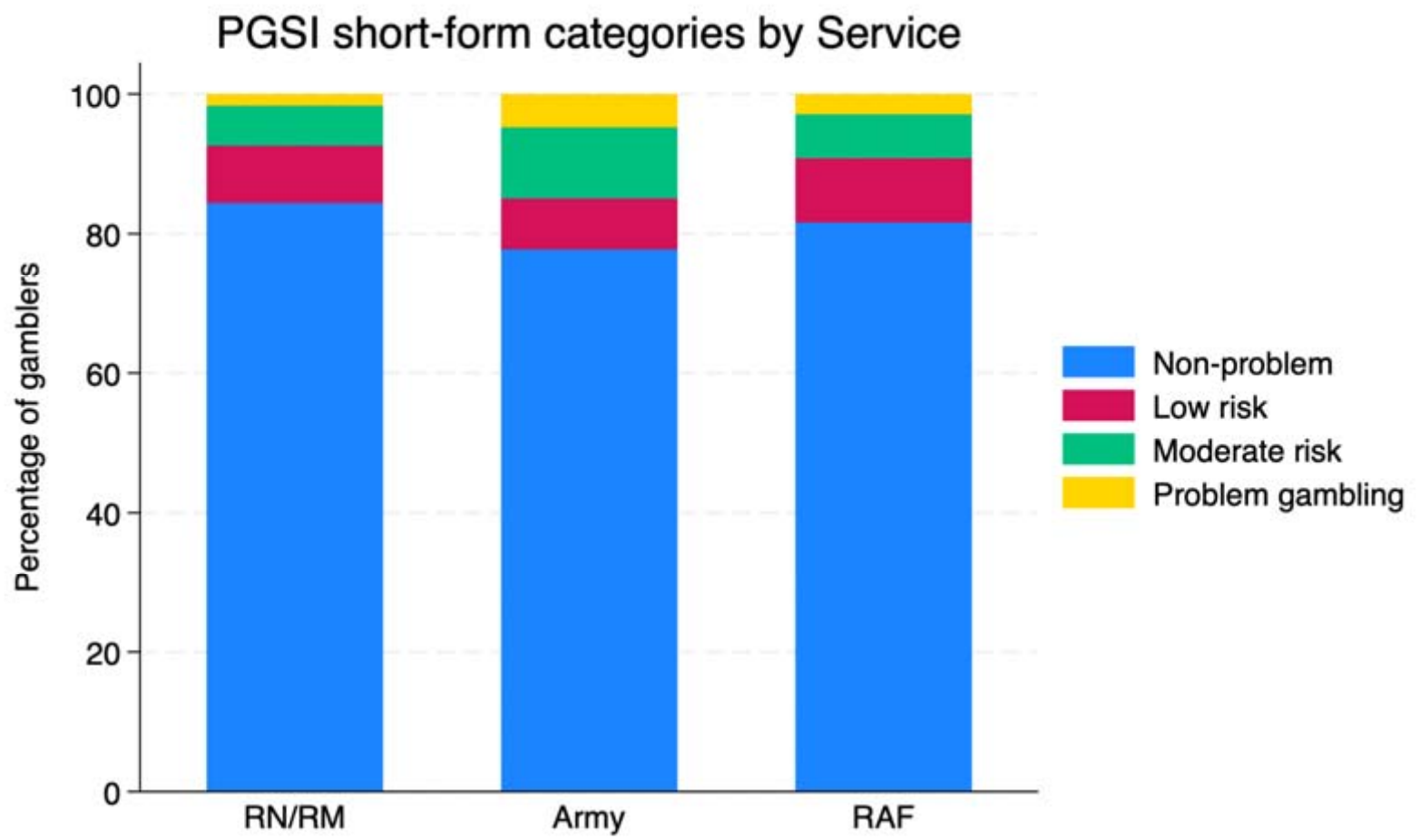
Unweighted distribution of past-year PGSI-SF risk categories among respondents who had ever gambled, by Service.

### Adjusted Service comparisons

Compared with RN/RM respondents, Army personnel had higher unadjusted odds of gambling participation (OR 1.34; 95% CI 1.07 to 1.67) and moderate-risk/problem gambling among personnel who gamble (OR 2.20; 95% CI 1.10 to 4.39). After adjustment, RAF respondents had higher odds of participation (aOR 1.35; 95% CI 1.02 to 1.79), while the Army comparison was less precise (aOR 1.11; 95% CI 0.86 to 1.42). Adjusted comparisons for moderate-risk/problem gambling were also imprecise (Army aOR 1.89, 95% CI 0.85 to 4.18; RAF aOR 1.59, 95% CI 0.68 to 3.73; Table 3). In particular, the RN/RM higher-risk group contained only nine respondents, limiting the precision of these comparisons.

**Table 3:** Unadjusted and adjusted odds ratios for gambling participation and moderate-risk/problem gambling among gamblers, by Service.

| **Outcome and model** | **Army versus RN/RM<br>OR or AOR (95% CI), *p* value** | **RAF versus RN/RM<br>OR or AOR (95% CI), *p* value** |
|---|---|---|
| Gambling participation: unadjusted | 1.34 (1.07 to 1.67), *p*=0.011 | 1.25 (0.97 to 1.61), p=0.081 |
| Gambling participation: adjusted | 1.11 (0.86 to 1.42), *p*=0.434 | 1.35 (1.02 to 1.79), p=0.035 |
| Moderate-risk/problem among gamblers: unadjusted | 2.20 (1.10 to 4.39), p=0.025 | 1.27 (0.59 to 2.72), *p*=0.539 |
| Moderate-risk/problem among gamblers: adjusted | 1.89 (0.85 to 4.18), p=0.117 | 1.59 (0.68 to 3.73), p=0.289 |

Note: RN/RM is the reference group. Each row contrasts the stated Service with RN/RM for the specified outcome; OR denotes unadjusted odds ratio and aOR denotes odds ratio adjusted for gender, age, ethnicity, rank and cumulative deployment. Models used robust standard errors and unweighted data. Respondents with unresolved gambling classifications were excluded before analysis.

### Health and welfare associations

In separate adjusted models, reported gambling participation was associated with alcohol misuse (aOR 1.35; 95% CI 1.20 to 1.53), harmful alcohol use (aOR 1.42; 95% CI 1.12 to 1.80), high burnout risk (aOR 1.22; 95% CI 1.07 to 1.39) and financial stress (aOR 1.44; 95% CI 1.17 to 1.76). Higher cohesion and leadership showed small inverse associations, while psychological distress, probable PTSD and higher morale were not clearly associated with participation after adjustment (Supplementary Table S3). Unadjusted distributions across participation and gambling-risk groups are provided in Supplementary Table S4.

Among those who gambled, moderate-risk/problem gambling was associated with a substantially different pattern of health and welfare needs. Compared with non-problem/low-risk gambling scores, this group more often met the harmful alcohol use threshold (19.7% versus 5.4%), screened positive for probable PTSD (12.6% versus 4.9%), reported suicidal ideation (14.4% versus 6.6%) or reported financial stress (22.1% versus 7.6%). In separate adjusted models with gambling risk as the outcome, associations were observed for harmful alcohol use (aOR 3.47; 95% CI 2.42 to 4.97), financial stress (aOR 2.80; 95% CI 2.02 to 3.88), suicidal ideation (aOR 2.62; 95% CI 1.80 to 3.81) and probable PTSD (aOR 2.47; 95% CI 1.65 to 3.70). Psychological distress, alcohol misuse, high burnout risk, bullying and loneliness were also positively associated; higher cohesion, leadership and morale showed inverse associations (Supplementary Table S3).

### Exploratory analyses and rare outcomes

In exploratory multinomial models, adjusted Service comparisons across low-risk, moderate-risk and problem-gambling categories were imprecise (Supplementary Table S2B). The estimate for OF3+ rank in the problem-gambling category was unstable and is not interpreted. Supplementary Figure S1 shows the associations with health and welfare indicators as outcomes rather than gambling risk. The direction of associations was similar, but the odds ratios are not directly interchangeable. Suicide attempt was reported by 34 respondents (21 reporting non-gambling and 13 reporting gambling) and self-harm by 70 (38 and 32, respectively). Among respondents with moderate-risk or problem gambling, four (1.2%) reported a suicide attempt and 12 (3.5%) reported self-harm. The corresponding figures among respondents with non-problem or low-risk scores were nine (0.4%) and 20 (0.9%) (Supplementary Table S4). These rare outcomes were not modelled because of small counts.

## Discussion

This study examined gambling participation and gambling-related risk, alongside mental health and welfare needs, in a large tri-service sample of serving UK Armed Forces personnel. Approximately two in five respondents reported having gambled, while 5.3% of the sample and 13.7% of gamblers were classified as having moderate-risk/problem gambling. Higher gambling risk was associated with harmful alcohol use, probable PTSD, suicidal ideation and financial stress. Gambling participation was more common in men.

Our findings add to the emerging literature on gambling among serving personnel. In an earlier RAF survey, 12.5% reported some PGSI-defined risk and 1.6% were classified as problem gamblers (Pritchard & Dymond, 2022). In the present RAF subsample, the corresponding figures were 7.0% and 1.1% respectively. However, it is important to note that the earlier study used the full nine-item PGSI, while this analysis used the three-item short form. Research in another tri-service sample of 608 personnel also reported associations between gambling-related risk and mental health (Jones, Champion, et al., 2025). Our findings extend this evidence, although Service comparisons require caution. Estimates for Army personnel were attenuated after adjustment, and only nine RN/RM personnel met the higher-risk threshold.

Among those classified as moderate-risk/problem, 50.3% met the alcohol misuse threshold and 19.7% met the harmful alcohol use threshold, compared with 31.2% and 5.4%, respectively, among those with scores indicating non-problem/low-risk. Probable PTSD was also more common (12.6% versus 4.9%). Risk increased across gambling caseness, with harmful alcohol use reported by 5.1% of those with non-problem gambling scores and 27.1% of those in the problem-gambling category. This pattern is consistent with overlapping alcohol and mental health needs described in earlier military research (Irizar et al., 2020; Jones, Champion, et al., 2025; Stevelink et al., 2018), although our study cannot establish whether psychological symptoms or alcohol problems preceded gambling-related difficulties due to its cross sectional nature.

Focusing on welfare, financial stress was reported by 22.1% of those described as at moderate-risk/problem gambling, compared with 7.6% of those at lower-risk, while bullying and loneliness were associated with higher gambling risk in adjusted analyses. These difficulties may contribute to gambling-related harm, arise from it or reflect shared circumstances. Suicidal ideation was reported by 14.4% of the higher-risk group versus 6.6% of lower-risk gamblers. Higher reported cohesion, leadership and morale were inversely associated with moderate-risk/problem gambling. This may reflect a protective role for supportive units, but the reverse direction is also plausible; with financial or psychological difficulties could influence how personnel experience their workplace. Social settings may offer support while also normalising gambling or alcohol consumption. Previous qualitative work with serving RAF personnel highlighted both occupational norms and barriers to seeking help (Champion et al., 2022). Further longitudinal and qualitative research is needed before these associations can be interpreted as protective effects.

There are practical implications for military health and welfare services. Gambling-related difficulties may warrant consideration when personnel present with harmful alcohol use, psychological symptoms, suicidal thoughts or financial pressures. Sensitive querying, clear information about confidentiality and access to non-stigmatising advice may help reduce barriers to disclosure. Support should recognise that gambling problems can affect family relationships and financial wellbeing as well as the individual.

This study benefits from a large sample drawn from all three Services and the inclusion of separate gambling-risk categories alongside mental health and welfare measures.

Recruitment was opportunistic, and Army and Regular personnel were over-represented. The sample proportions cannot therefore be interpreted as estimates of national prevalence. The anonymous survey may have reduced concerns about disclosure, but self-report, recall and possible reluctance to disclose gambling difficulties remain relevant. The three-item PGSI is a brief screen rather than a clinical diagnosis, and its suitability for comparisons by Service and rank has not been established in this sample (Gambling Commission, 2021; Volberg & Williams, 2012). Small cell sizes with 11% missing data, unmeasured confounding, separate exploratory health models and lack of survey-unit clustering further limit inference.

In this tri-service sample, gambling-related risk was associated with harmful alcohol use, psychological symptoms, suicidal ideation and financial pressures. Distinguishing gambling participation from gambling-related harm is essential. These findings support further evaluation of confidential and proportionate ways to recognise and address gambling-related difficulties alongside other military health and welfare needs.

## Data Availability

The data used in this study are held by the UK Ministry of Defence and are not publicly available.

## Acknowledgements

None

## Supplementary material

**Supplementary Table S1.**
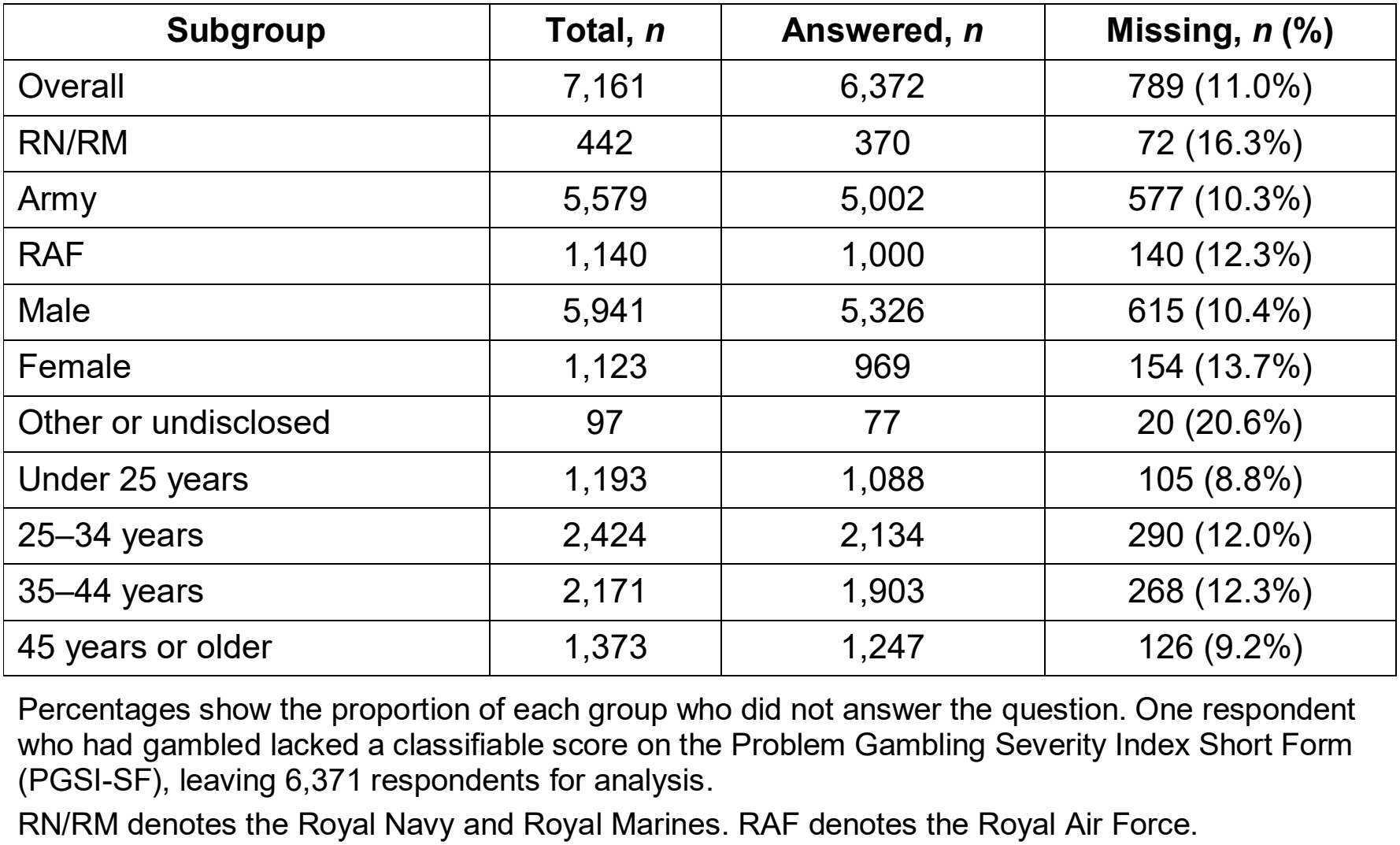
Responses to the lifetime gambling question among 7,161 eligible respondents by Service, gender and age.

| **Subgroup** | **Total, *n*** | **Answered, *n*** | **Missing, *n* (%)** |
|---|---|---|---|
| Overall | 7,161 | 6,372 | 789 (11.0%) |
| RN/RM | 442 | 370 | 72 (16.3%) |
| Army | 5,579 | 5,002 | 577 (10.3%) |
| RAF | 1,140 | 1,000 | 140 (12.3%) |
| Male | 5,941 | 5,326 | 615 (10.4%) |
| Female | 1,123 | 969 | 154 (13.7%) |
| Other or undisclosed | 97 | 77 | 20 (20.6%) |
| Under 25 years | 1,193 | 1,088 | 105 (8.8%) |
| 25–34 years | 2,424 | 2,134 | 290 (12.0%) |
| 35–44 years | 2,171 | 1,903 | 268 (12.3%) |
| 45 years or older | 1,373 | 1,247 | 126 (9.2%) |

Percentages show the proportion of each group who did not answer the question. One respondent who had gambled lacked a classifiable score on the Problem Gambling Severity Index Short Form (PGSI-SF), leaving 6,371 respondents for analysis.
RN/RM denotes the Royal Navy and Royal Marines. RAF denotes the Royal Air Force.

**Supplementary Table S2.** Demographic and military characteristics associated with lifetime gambling participation and past-year gambling risk.

| **A. Logistic regression** | **Lifetime participation<br>*n*=6,241** |  | **Higher risk<br>*n*=2,444** |  | **Sensitivity analysis<br>*n*=5,721** |  |
| **Covariate (reference)** | **aOR<br>(95% CI)** | ***p*** | **aOR<br>(95% CI)** | ***p*** | **aOR<br>(95% CI)** | ***p*** |
|---|---|---|---|---|---|---|
| Army (RN/RM) | 1.11<br>(0.86–1.42) | 0.434 | 1.89<br>(0.85–4.18) | 0.117 | 1.077<br>(0.828–1.401) | 0.579 |
| RAF (RN/RM) | 1.35<br>(1.02–1.79) | 0.035 | 1.59<br>(0.68–3.73) | 0.289 | 1.284<br>(0.959–1.718) | 0.093 |
| Female (male) | 0.23<br>(0.19–0.27) | <0.001 | 0.58<br>(0.31–1.08) | 0.088 | 0.246<br>(0.201–0.302) | <0.001 |
| Age 25–34 (under 25) | 1.31<br>(1.09–1.59) | 0.005 | 0.71<br>(0.48–1.04) | 0.081 | 1.383<br>(1.123–1.703) | 0.002 |
| Age 35–44 (under 25) | 1.27<br>(1.01–1.60) | 0.044 | 0.78<br>(0.48–1.26) | 0.314 | 1.322<br>(1.028–1.699) | 0.030 |
| Age 45+ (under 25) | 0.70<br>(0.53–0.92) | 0.010 | 0.44<br>(0.21–0.92) | 0.030 | 0.775<br>(0.578–1.038) | 0.087 |
| Nepalese (White) | 0.19<br>(0.15–0.24) | <0.001 | 0.86<br>(0.47–1.60) | 0.641 | 0.189<br>(0.142–0.250) | <0.001 |
| Fijian (White) | 0.50<br>(0.36–0.70) | <0.001 | 1.52<br>(0.81–2.84) | 0.191 | 0.483<br>(0.330–0.707) | <0.001 |
| Other minority ethnic groups (White) | 0.64<br>(0.51–0.81) | <0.001 | 1.95<br>(1.25–3.05) | 0.003 | 0.562<br>(0.429–0.735) | <0.001 |
| OF3+ (OR1–2) | 0.66<br>(0.51–0.86) | 0.002 | 0.25<br>(0.12–0.55) | 0.001 | 0.786<br>(0.594–1.039) | 0.091 |
| OF1–2 (OR1–2) | 0.95<br>(0.74–1.21) | 0.658 | 0.34<br>(0.17–0.67) | 0.002 | 1.132<br>(0.870–1.473) | 0.355 |
| OR5–9 (OR1–2) | 1.33<br>(1.06–1.68) | 0.013 | 0.73<br>(0.44–1.20) | 0.213 | 1.440<br>(1.125–1.844) | 0.004 |
| OR3–4 (OR1–2) | 1.31<br>(1.08–1.57) | 0.005 | 1.37<br>(0.93–2.00) | 0.111 | 1.231<br>(1.003–1.510) | 0.047 |
| <4 months deployed (none) | 1.14<br>(0.96–1.36) | 0.132 | 0.86<br>(0.55–1.32) | 0.484 | 1.161<br>(0.963–1.400) | 0.117 |
| 4–12 months deployed (none) | 1.09<br>(0.95–1.24) | 0.208 | 1.00<br>(0.74–1.34) | 0.979 | 1.085<br>(0.941–1.250) | 0.260 |
| >12 months deployed (none) | 0.95<br>(0.80–1.13) | 0.561 | 1.17<br>(0.83–1.67) | 0.373 | 0.966<br>(0.802–1.164) | 0.720 |
| **B. Multinomial regression** | **Low risk** |  | **Moderate risk** |  | **Problem gambling** |  |
| **Service (reference)** | **RRR<br>(95% CI)** | ***p*** | **RRR<br>(95% CI)** | ***p*** | **RRR<br>(95% CI)** | ***p*** |
| Army (RN/RM) | 0.661<br>(0.328–1.332) | 0.246 | 1.874<br>(0.736–4.770) | 0.188 | 1.633<br>(0.378–7.059) | 0.511 |
| RAF (RN/RM) | 0.953<br>(0.444–2.044) | 0.902 | 1.543<br>(0.564–4.222) | 0.399 | 1.652<br>(0.348–7.827) | 0.527 |

**Supplementary Table S3.**
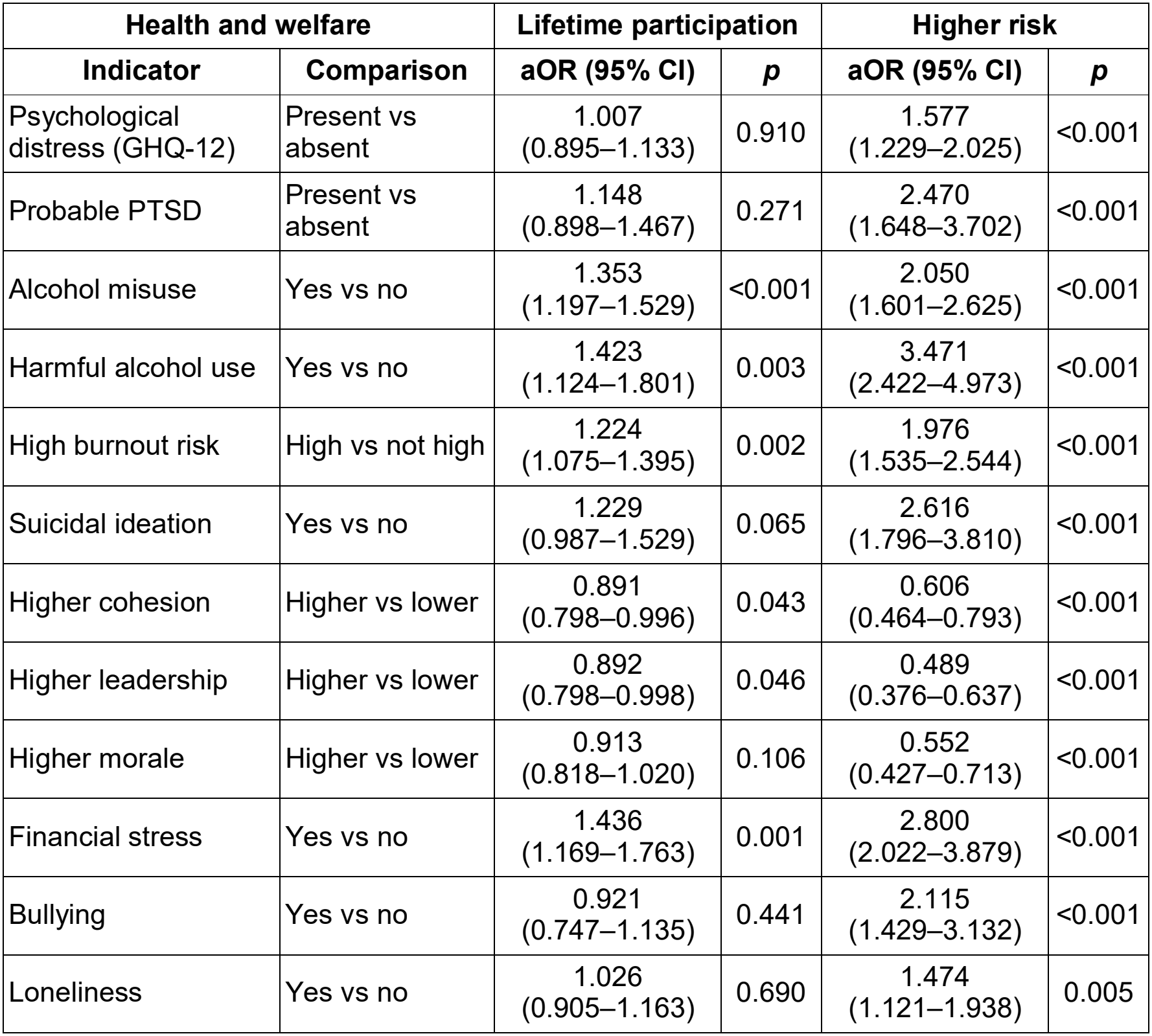
Adjusted associations of health and welfare indicators with lifetime gambling participation and past-year gambling risk.

**Supplementary Table S4.** Health and welfare indicators by gambling history and past-year PGSI-SF risk group.

| **Indicator** | **Never gambled<br>*n*=3,885** | **Ever gambled<br>*n*=2,486** | **Non-problem or low risk<br>*n*=2,146** | **Moderate risk or problem gambling<br>*n*=340** |
|---|---|---|---|---|
| Psychological distress (GHQ-12) | 1,211 (31.2%) | 807 (32.5%) | 668 (31.1%) | 139 (40.9%) |
| Probable PTSD | 200 (5.1%) | 148 (6.0%) | 105 (4.9%) | 43 (12.6%) |
| Alcohol misuse | 875 (22.5%) | 841 (33.8%) | 670 (31.2%) | 171 (50.3%) |
| Harmful alcohol use | 166 (4.3%) | 182 (7.3%) | 115 (5.4%) | 67 (19.7%) |
| High burnout risk | 770 (19.8%) | 618 (24.9%) | 483 (22.5%) | 135 (39.7%) |
| Suicidal ideation | 236 (6.1%) | 191 (7.7%) | 142 (6.6%) | 49 (14.4%) |
| Higher cohesion | 1,724 (44.4%) | 992 (39.9%) | 900 (41.9%) | 92 (27.1%) |
| Higher leadership | 2,221 (57.2%) | 1,273 (51.2%) | 1,168 (54.4%) | 105 (30.9%) |
| Higher morale | 2,082 (53.6%) | 1,176 (47.3%) | 1,069 (49.8%) | 107 (31.5%) |
| Financial stress | 224 (5.8%) | 238 (9.6%) | 163 (7.6%) | 75 (22.1%) |
| Bullying | 361 (9.3%) | 192 (7.7%) | 149 (6.9%) | 43 (12.6%) |
| Loneliness | 1,062 (27.3%) | 664 (26.7%) | 561 (26.1%) | 103 (30.3%) |
| Suicide attempt | 21 (0.5%) | 13 (0.5%) | 9 (0.4%) | 4 (1.2%) |
| Self-harm | 38 (1.0%) | 32 (1.3%) | 20 (0.9%) | 12 (3.5%) |

Values are counts and column percentages. The last two columns divide those who had ever gambled into non-problem or low-risk gambling (PGSI-SF 0–1) and moderate-risk or problem gambling (PGSI-SF 2–9).

**Supplementary Figure S1.**
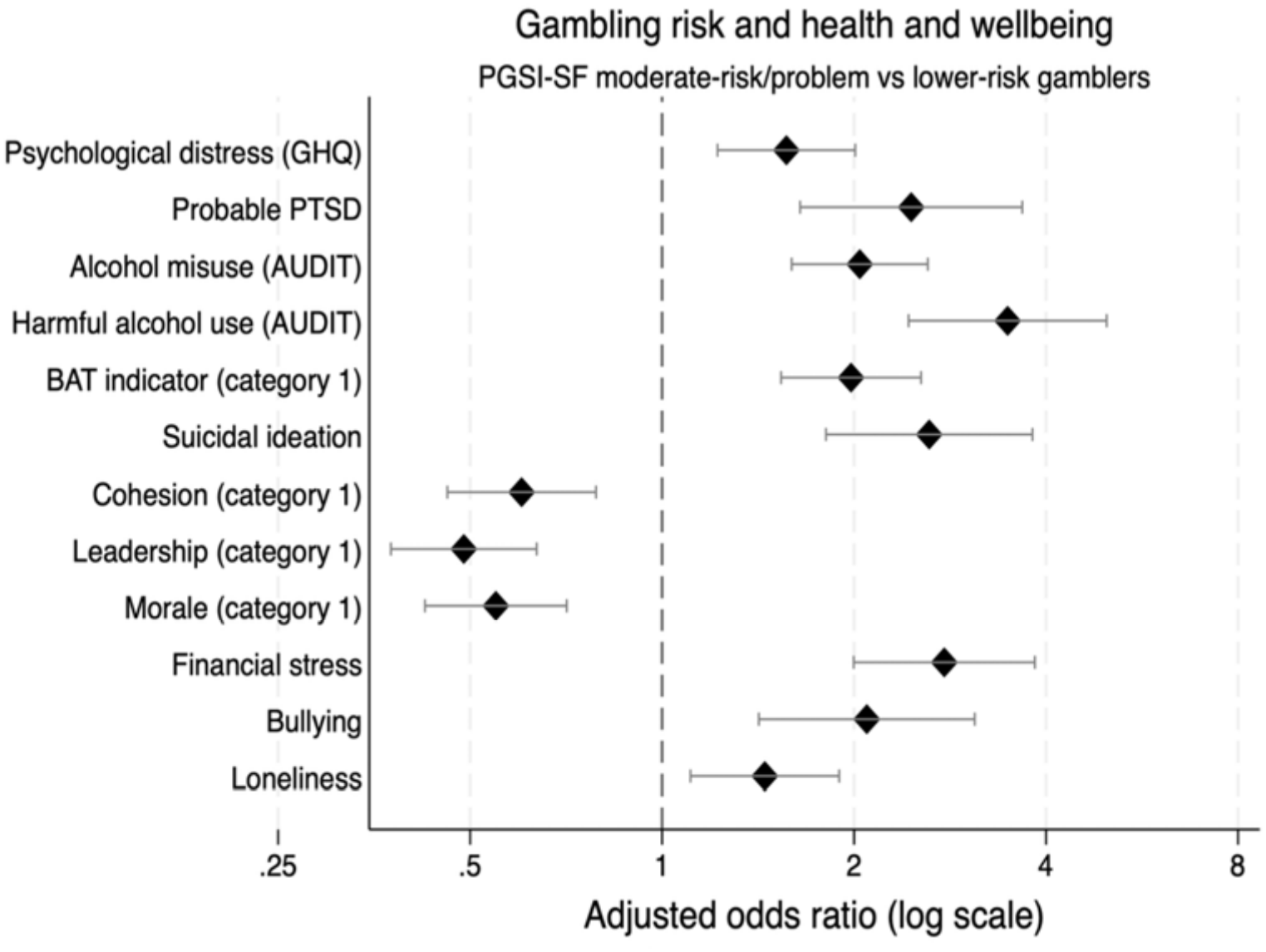
Adjusted odds ratios and 95% confidence intervals for health and welfare outcomes among respondents who had ever gambled. Each model used one health or welfare indicator as the outcome and compared PGSI-SF scores of 2–9 with scores of 0–1 (*n*=2,444 per model). Models adjusted for Service, gender, age band, ethnicity, rank and cumulative deployment and used robust standard errors. For the Burnout Assessment Tool (BAT-12), category 1 indicates high burnout risk. For cohesion, leadership and morale, category 1 indicates a higher score.

